# Preschool cognitive function and mortality through age 51 years

**DOI:** 10.64898/2026.12.16.26370638

**Authors:** G. David Batty, Seyed Ehsan Mousavi, Mark Hamer, Ian J Deary

**Affiliations:** Department of Epidemiology and Public Health, University College London, London, UK; Department of Community Medicine, Tabriz University of Medical Sciences, Tabriz, Iran; Division of Surgery and Interventional Science, University College London, London, UK; Lothian Birth Cohorts, Department of Psychology, University of Edinburgh, Edinburgh, UK

## Abstract

**Importance:** It is well established that higher childhood (pre-morbid) cognitive function is linked to a lower risk of adult mortality, but separating the influence of education from that of cognitive function has not been possible.

**Objective:** To examine the association of childhood cognitive function measured before formal schooling with mortality across the life course.

**Design:** Prospective birth cohort study (1970 British Cohort Study) with cognitive testing at age 5 years (1975) and follow-up for mortality to age 51 years (2021). Data were analyzed from June 2026 to December 2026.

**Setting:** England, Scotland, and Wales.

**Participants:** A total of 18032 births (8655 females) in 1970, of whom 11571 children had complete cognitive test data at age 5 years.

**Exposures:** The primary exposure was general cognitive function as ascertained at age 5 years using four widely used tests: the Human Figure Drawing Test, a Copying Designs Test, the English Picture Vocabulary Test, and the Profile Test.

**Main Outcomes and Measures:** The primary outcome was mortality by age 51 years. The secondary outcome was mortality at different points across the life course.

**Results:** In an analytical sample of 11571 children (5610 females), 315 deaths occurred by age 51. After adjusting for birth weight, family socioeconomic status, and childhood psychological distress, children in the highest quartile of cognitive function had lower odds of death by age 51 than those in the lowest (odds ratio [95% confidence interval]: 0.68 [0.49; 0.95]). Odds of death were similarly lower in the three upper quartiles than in the lowest (p-value [trend] 0.018). This inverse association between cognitive function and mortality was evident by age 26 years and remained across the life course. The strength of the association for cognitive function with mortality was similar to that apparent for other early-life characteristics, including greater birth weight (per one standard deviation higher 0.86 [0.77; 0.97]), high family socioeconomic status (versus low: 0.84 [0.46; 1.43]), and low childhood distress (versus high: 0.72 [0.55; 0.95]).

**Conclusions and Relevance:** In a unique study, higher cognitive function at age 5 was associated with lower mortality across the life course through to the sixth decade. These observations appear to be independent of formal education.

**Key Points:** *Question:* Is cognitive function measured before any formal education associated with mortality through age 51 years?

*Findings:* In this cohort study, 11571 children (5610 girls) took cognitive tests under research-worker supervision in the home at age 5 years, before school entry, and 315 died by age 51 years. After adjustment for other early-life risk factors, higher test scores were associated with significantly lower odds of death.

*Meaning:* Higher cognitive function before formal education was associated with lower mortality to age 51 years, so schooling does not appear to explain this association.

## Introduction

Cognitive function – also known as mental ability and intelligence – refers to the capacity to learn, reason, and solve problems.^1^ Population-based cohort studies show lower mortality rates in middle- and older-aged adults with higher scores on standard cognitive tests.^2^ These findings are also apparent when cognitive function is assessed in childhood or adolescence, when scores are premorbid.^3^

A perennial challenge to interpretation of these findings is separating the contribution of childhood cognition from that of education, with which it is strongly correlated.^4^ While statistical adjustment for educational achievement can be made, a more effective strategy would be to use cognitive test scores obtained before any formal education. To date, however, studies have relied on the testing of cognitive function at ages when children have been exposed to schooling for some years.^5^ For the first time to our knowledge, we examined the association between preschool cognitive test scores and death rates over the following 46 years.

## Methods

Described in detail elsewhere, the 1970 British Cohort Study is a population-based, ongoing, closed longitudinal study of 18032 babies.^6^ Since birth, there have been 12 resurveys of study members up to age 51 years. Sex was recorded by the attending midwife at birth. Most of the cohort were born to UK or European parents (93%) and are therefore likely to be White race/ethnicity.^7^ Ethical approval was provided by the NHS Research Ethics Committee (14/LO/0371). All participants gave written consent. This manuscript follows the Strengthening the Reporting of Observational Studies in Epidemiology (STROBE) reporting guideline.^8^

Research workers home-administered four cognitive ability tests to children at age 5 (mean 5.04, SD 0.11) before entry to elementary (primary) school (eMethods in the Supplement). Inter-test correlations were directionally consistent, such that children who performed well on one test tended to perform well on others, and ranged in magnitude from 0.17 to 0.40 (all p-values <0.001) (eTable 1 in the Supplement). Scores from these tests were aggregated by deriving a value for general cognitive ability (‘*g*’) using principal component analysis. The first unrotated principal component accounted for 45% of the total variance. Scores were standardized to a mean (SD) of 100 (15).

**Table 1.**
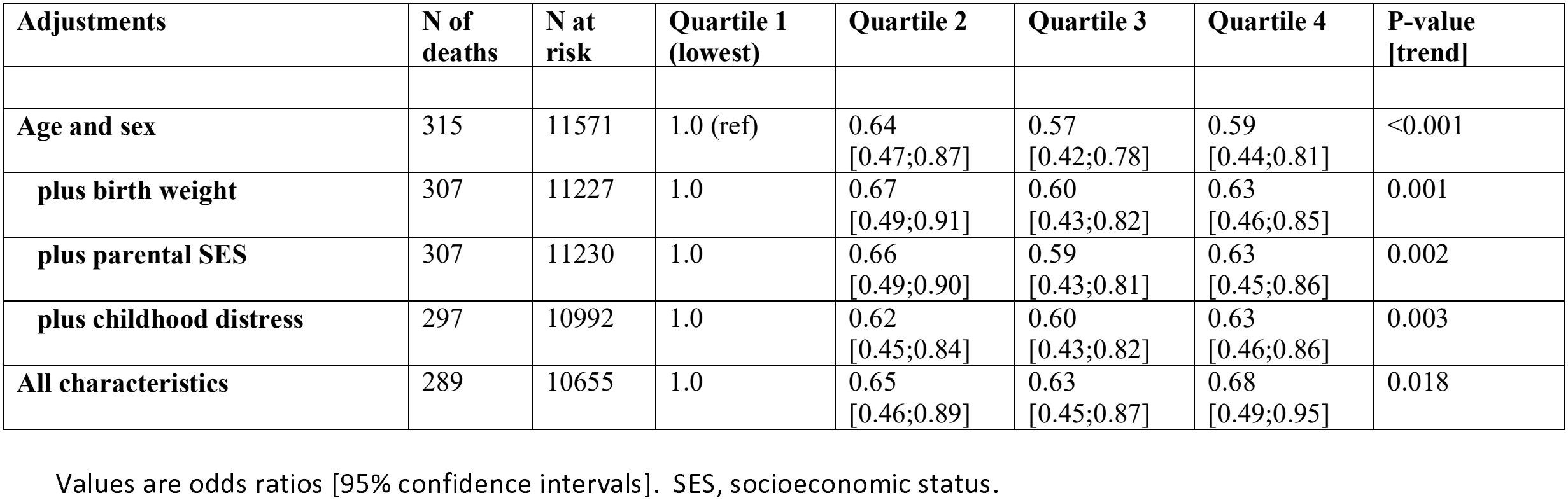
Cognitive function at age 5 and risk of mortality by age 51.

Birth weight (grams) was extracted from medical records and study member psychological distress was measured using the parent-administered Rutter Scale at age 5.^9^ Family socioeconomic status was based on paternal occupation at birth or, if this was missing, that of the mother.^10^ Vital status from the cognitive assessment at age 5 (1975 resurvey) to age 51 (2021 resurvey) was ascertained for each resurvey via linkage to a national registry and/or notifications by family members during fieldwork.

Odds ratios with 95% confidence intervals for death were estimated using logistic regression, adjusted first for age and sex and then for birth weight, family socioeconomic status, and childhood distress, separately and together. Data were analyzed from June 2026 to December 2026 using R version 4.3.3 (Vienna, Austria).

## Results

Of the 18032 births in this cohort, 35.8% (N=6461) had no or incomplete cognitive test data at age 5, including 561 who died before this age, with a further 5.1% (N=916) missing data for covariates (eTable 2 in the Supplement). Included and excluded participants did not differ in cognitive scores, mortality risk, or the association between them.

**Table 2.** One standard deviation higher cognitive score and mortality at different stages of the life course.

| **Follow-up** | **Number of deaths** | **OR [95%CI]** | **p-value** |
|---|---|---|---|
| Age 10 | 9 | -- | -- |
| Age 16 | 28 | 0.90 [0.61;1.33] | 0.600 |
| Age 26 | 87 | 0.81 [0.65;1.00] | 0.053 |
| Age 30 | 114 | 0.82 [0.68;1.00] | 0.045 |
| Age 34 | 149 | 0.88 [0.74;1.04] | 0.126 |
| Age 38 | 189 | 0.88 [0.76;1.02] | 0.097 |
| Age 42 | 240 | 0.83 [0.73;0.95] | 0.007 |
| Age 46 | 255 | 0.85 [0.75;0.96] | 0.011 |
| Age 51 | 289 | 0.83 [0.74;0.94] | 0.003 |

Odds ratios are adjusted for all covariates given in table 1 and therefore based on the non-missing sample of 10655 individuals. Odds ratios for mortality by age 10 could not be computed owing to the low number of deaths.

Children with higher cognitive scores had more favorable levels of these covariates (eTable 3 in the Supplement). That is, those in the highest test scoring quartile were almost five times more likely to be raised by parents employed in the professional classes, were half as likely to have high distress scores, and tended to be heavier at birth.

Among 11571 children (5610 girls), 315 died between ages 5 and 51 years (table 1). In age- and sex-adjusted analyses, children in the highest quartile of cognitive scores had lower odds of death by age 51 than those in the lowest (odds ratio [95% confidence interval]: 0.59 [0.44; 0.81]). There was little attenuation of this association after separate adjustment for birth weight, family SES, or childhood distress. After mutual adjustment, the association was slightly attenuated but remained statistically significant (0.68 [0.49; 0.95]). The trend across quartiles (p-value [trend] 0.018) largely reflected higher mortality in the lowest quartile. Odds ratios per 1-SD higher score showed the same pattern of attenuation (age- and sex-adjusted: 0.80 [0.71; 0.89]; fully adjusted: 0.83 [0.74; 0.94]) (figure 1).

**Figure 1.**
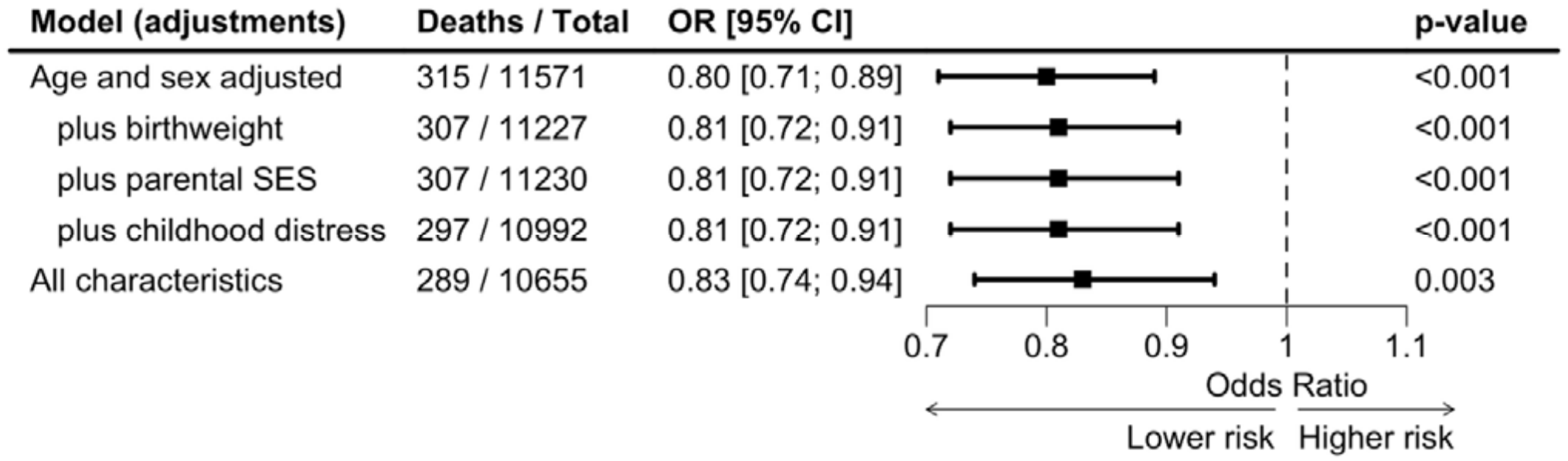
Cognitive function at age 5 and risk of mortality by age 51. Odds ratios (95% confidence interval) are for a one standard deviation higher cognitive score

Next, we computed the association with mortality by each of the 9 resurveys (table 2). In analyses adjusting for all covariates, higher cognitive function was associated with lower mortality at each age point. By age 26, the magnitude of this relationship (0.81 [0.65; 1.00]) was similar to that seen by age 51 (0.83 [0.74; 0.94]), although a conventional level of statistical significance was not attained in all analyses.

We contextualized our results for cognitive function by comparing them with other early-life risk factors for premature mortality. The age- and sex-adjusted associations of birth weight (per one standard deviation higher: 0.86 [0.77; 0.97]), high (professional) family socioeconomic status (versus low [partly skilled/Unskilled]: 0.84 [0.46; 1.43]), and low childhood distress (versus high [>80th centile]: 0.72 [0.55; 0.95]) with mortality risk were commensurate with that for the highest quartile of cognitive function (0.59 [0.44; 0.81]).

We carried out some sensitivity analyses. First, although cognitive function was measured at age 5 when age-related chronic disease is less common than at any other stage of the subsequent life course, some children would have been experiencing adverse health that could have negatively influenced their cognitive test score and also led to premature mortality. Reasoning that deaths ascribed to major pediatric health problems would have occurred in the early period of follow-up, we dropped events between age 5 and 16 (28 deaths) and recomputed our regression models. In these analyses (261 deaths in 10627 individuals), the fully adjusted odds ratio per 1-SD higher score (0.82 [0.73; 0.93]) was essentially unchanged. Second, we examined the individual performance of the four cognitive tests that comprised the general cognitive score in our analyses. Fully adjusted associations per 1-SD higher test score were strongest for the English Picture Vocabulary Test (0.77 [0.68; 0.86]) and weaker for the Human Figure Drawing Test (0.90 [0.80; 1.02]), the Copying Designs Test (0.90 [0.80; 1.02]), and the Profile Test (1.00 [0.89; 1.12]).

## Discussion

In this unique study, after adjustment for confounding factors, cognitive function measured before entry to elementary school predicted mortality into the sixth decade of life (multiply-adjusted OR: 0.83 [0.74; 0.94]). Our findings suggest that the association between cognitive function and mortality may therefore be independent of formal education. Our results accord with those from a meta-analysis of 16 studies^5^ in which cognitive function was measured in older children and young adults (per 1-SD higher score: 0.76 [0.75; 0.77]). That test-retest reliability (stability) is lower in preschool than in older children means our odds ratios probably underestimate the true strength of the cognition-death relationship.^11^

While the association was not explained by adjustment for the confounding factors employed here, inevitably, we will not have captured the full array. Nonetheless, the seemingly robust effects bring into focus the potential mechanisms linking higher cognitive function to lower mortality.

Elsewhere, we have shown that higher childhood cognitive function is related to more favorable levels of lifestyle risk factors for chronic disease in middle age, including cigarette smoking, alcohol consumption, physical activity, and body weight.^12,13^ However, risk pathways are likely to be outcome-specific, and chronic disease is not common in middle-aged men and women. While there were too few events to carry out cause of death analysis, many are likely to have been from unintentional and intentional injury, for which risk perception^14^ (e.g., road traffic injuries) and mental illness^15^ (e.g., via suicide) are plausible mechanisms.

In conclusion, in the present study, higher cognitive function at age 5 was associated with lower mortality across the life course through to the sixth decade. These observations appear to be independent of formal education.

## Funding

This paper received no direct funding. GDB is supported by the UK Medical Research Council (MR/P023444/1) and the US National Institute on Aging (1R56AG052519-01, 1R01AG052519-01A1), and IJD the US National Institutes of Health (R01AG054628 and U01AG083829) and by the UK Biotechnology and Biological Sciences Research Council and Economic and Social Research Council (BB/W008793/1).

## Role of the Funder/Sponsor

The funders had no role in the design and conduct of the study; collection, management, analysis, and interpretation of the data; preparation, review, or approval of the manuscript; and decision to submit the manuscript for publication.

## Contributions

GDB generated the idea for the present manuscript, developed an analytical plan, and wrote the manuscript. IJD and MH commented on a draft of the manuscript. SEM built the dataset, developed an analytical plan, conducted the data analyses, prepared displayable items, and commented on a draft of the manuscript. SEM had full access to all the data in the study and takes responsibility for the integrity of the data and the accuracy of the data analysis.

## Data acquisition

Data from the 1970 British Cohort Study are freely available to download via the UK Data Service (https://ukdataservice.ac.uk/) and not from the authors.

## Conflict of Interest Disclosures

None.

## Notes

### Competing Interest Statement

The authors have declared no competing interest.

### Author Declarations

Ethical approval was provided by the NHS Research Ethics Committee (14/LO/0371).

