## Supplemental file for "Preschool cognitive function and mortality through age 51 years"

eMethods. Cognitive tests administered at age 5

eTable 1. Inter-test correlations for cognitive test scores at age 5

eTable 2. Study member characteristics according to inclusion in the analytical sample

eTable 3. Study member characteristics according to cognitive function at age 5

**eMethods. Cognitive tests administered at age 5**

| **Test** | **Description** |
| --- | --- |
| **Human Figure Drawing Test** | The Human Figure Drawing Test was a modified version of the Draw-a-Man Test, originally devised in the 1920s by Goodenough and developed by Harris as a measure of intellectual maturity. Scores on the test correlate with conventional tests of cognitive function (approximately r = 0.5). Children were asked to ‘‘make a picture of a man or lady’’, and to draw a whole person. When they had finished, they were asked what the drawing was and what various parts of the drawing were and to label them. They were then requested to draw another picture of the opposite sex depicted in the first drawing, and the same process was repeated. The drawings produced by the children were scored using an adapted version of the Harris–Goodenough scale, based on 30 developmental items. |
| **Copying Designs Test** | The Copying Designs Test is a measure of visual–motor coordination. Children were asked to make two copies of eight designs. |
| **English Picture Vocabulary Test** | The English Picture Vocabulary Test is an adaptation of the American Peabody Picture Vocabulary Test. It consists of a series of 56 sets of four different pictures with a particular word associated with each set of four pictures. The children were asked to point out the one picture that corresponds to the given word. |
| **Profile Test** | In the Profile Test, children were shown an incomplete profile of a head, asked what it was, and then requested to complete the drawing and to identify and label the various parts. |

**eTable 1. Inter-test correlations for cognitive test scores at age 5**

|  | **English Picture Vocabulary Test** | **Profile Test** | **Copying Designs Test** | **Human Figure Drawing Test** |
| --- | --- | --- | --- | --- |
| **English Picture Vocabulary Test** | 1 | 0.19 (<0.001) | 0.35 (<0.001) | 0.25 (<0.001) |
| **Profile Test** |  | 1 | 0.17 (<0.001) | 0.22 (<0.001) |
| **Copying Designs Test** |  |  | 1 | 0.40 (<0.001) |
| **Human Figure Drawing Test** |  |  |  | 1 |

Results are correlation coefficient (p-value). Analyses are based on 10655 children

**eTable 2. Study member characteristics according to inclusion in the analytical sample**

|  |  | **Analytical sample** | **Excluded sample** | **p-value** |
| --- | --- | --- | --- | --- |
| Number of people |  | 10655 | 7377 |  |
| Cognitive function at age 5, median [IQR] | | 100.4  [90.1, 110.5] | 99.4  [89.4, 109.8] | 0.125 |
| Sex, n (%) | Male | 5488 (51.5) | 3889 (52.7) | 0.113 |
|  | Female | 5167 (48.5) | 3488 (47.3) |  |
| Parental SES at birth, n (%) | I professional | 564 (5.3) | 271 (4.6) | <0.001 |
|  | II managerial technical | 1399 (13.1) | 759 (12.9) |  |
|  | IIINM skilled nonmanual | 1498 (14.1) | 738 (12.5) |  |
|  | IIIM skilled manual | 4904 (46.0) | 2468 (41.8) |  |
|  | IV-V partly skilled/Unskilled | 2290 (21.5) | 1669 (28.3) |  |
| Birthweight, g, mean (SD) | | 3322.1  (525.6) | 3168.0 (657.0) | <0.001 |
| Psychological distress at age 5, n (%) | High | 1974 (18.5) | 424 (23.9) | <0.001 |
|  | Low | 8681 (81.5) | 1351 (76.1) |  |
| Mortality by age 5 (%) | Alive | 10655 (100.0) | 6816 (92.4) | <0.001 |
|  | Death | 0 | 561 (7.6) |  |
| Mortality between age 5 and 51 (%) | Alive | 10366 (97.3) | 6625 (97.2) | 0.759 |
|  | Death | 289 (2.7) | 191 (2.8) |  |
| Sex-adjusted odds ratio (95% CI) for death by age 51 (analytical vs. excluded sample) |  | 0.97 (0.65;1.47) | 1.0  (ref) |  |
| Sex-adjusted odds ratio (95% CI) for death by age 51 (per one SD higher cognitive score) |  | 0.80 (0.71;0.90) | 0.75 (0.51;1.11) |  |

**eTable 3. Study member characteristics according to cognitive function at age 5**

|  |  | **Quartile 1** | **Quartile 2** | **Quartile 3** | **Quartile 4** | **p-value** |
| --- | --- | --- | --- | --- | --- | --- |
| Number of people |  | 2654 | 2651 | 2674 | 2676 |  |
| Cognitive function at age 5, median [IQR] | | 82.5  [76.3, 86.7] | 95.4  [92.8, 98.1] | 105.2  [102.8, 107.7] | 117.6  [113.6, 122.6] | <0.001 |
| Sex, n (%) | Male | 1407 (53.0) | 1309 (49.4) | 1345 (50.3) | 1427 (53.3) | 0.006 |
|  | Female | 1247 (47.0) | 1342 (50.6) | 1329 (49.7) | 1249 (46.7) |  |
| Parental SES at birth, n (%) | I professional | 50 (1.9) | 118 (4.5) | 159 (5.9) | 237 (8.9) | <0.001 |
|  | II managerial technical | 215 (8.1) | 304 (11.5) | 370 (13.8) | 510 (19.1) |  |
|  | IIINM skilled nonmanual | 246 (9.3) | 366 (13.8) | 418 (15.6) | 468 (17.5) |  |
|  | IIIM skilled manual | 1280 (48.2) | 1303 (49.2) | 1248 (46.7) | 1073 (40.1) |  |
|  | IV-V partly skilled/Unskilled | 863 (32.5) | 560 (21.1) | 479 (17.9) | 388 (14.5) |  |
| Birthweight, g, mean (SD) | | 3222.6 (534.7) | 3322.8 (534.7) | 3351.7 (513.8) | 3390.5 (504.4) | <0.001 |
| Psychological distress at age 5, n (%) | |  |  |  |  |  |
|  | High | 680 (25.6) | 491 (18.5) | 440 (16.5) | 363 (13.6) | <0.001 |
|  | Low | 1974 (74.4) | 2160 (81.5) | 2234 (83.5) | 2313 (86.4) |  |
| Mortality by age 51 (%) | Alive | 2552 (96.2) | 2589 (97.7) | 2614 (97.8) | 2611 (97.6) | 0.001 |
|  | Death | 102 (3.8) | 62 (2.3) | 60 (2.2) | 65 (2.4) |  |
| Sex-adjusted odds ratio (95% confidence interval) for death |  | 1  (ref) | 0.62 (0.44;0.85) | 0.59 (0.43;0.82) | 0.62 (0.45;0.85) | 0.002 |
